# Effects of Pilates, cognitive behavioural therapy and their combination on serum cortisol among Nigerian undergraduates: protocol for a four-arm randomised controlled trial

**DOI:** 10.64898/2026.12.07.26369890

**Authors:** Chukwuenyegom Joseph Egbumike, Fruitful Ngelale George, Santeley Ebosele, Nwofoke Boniface Ukwah, Basil Chukwuemeka Udeh, Nelson Onyebuchi Okebanama, Ifeyinwa Maureen Okeke, Ikechukwu Charles Ezema, Ogochukwu Kelechi Onyeso

## Abstract

**Introduction:** Stress is common among university undergraduates and may adversely affect physiological functioning and psychological well-being. Although Pilates and Cognitive Behavioural Therapy (CBT) independently show promise for stress management, comparative evidence regarding their effects on physiological stress biomarkers remains limited. This study will compare the effects of Pilates, CBT and their combination on serum cortisol levels among Nigerian undergraduates.

**Methods and analysis:** This four-arm, parallel-group randomised controlled trial will recruit 60 undergraduates aged 18–30 years with moderate-to-high perceived stress (PSS-10 ≥14) at Evangel University, Okpoto, Ebonyi State, Nigeria. Volunteers will be randomly allocated (1:1:1:1) to Pilates, CBT, combined Pilates and CBT, or usual-activity control groups (15 per group). Each active group will receive two supervised group sessions per week for six weeks; the combined group will receive one session of each. Serum cortisol will be measured by fluorescence immunoassay in fasting venous blood samples collected between 08:00 and 09:00 hours at baseline, week 3 and week 6; week 6 is the primary endpoint and week 3 is an intermediate assessment. Secondary outcomes (perceived stress, academic stress, depression, anxiety and stress symptoms, resting heart rate and blood pressure) will be assessed at baseline and week 6. The primary analysis, by intention to treat, will use a linear mixed-effects model to estimate the difference in week-6 cortisol between each active group and the control group, with 95% confidence intervals.

**Ethics and dissemination:** Ethical approval was obtained from the Molecular Pathology Institute Health Research Ethics Committee, Enugu, Nigeria (Approval No. 43893_40224_4737; 13 August 2026). Institutional permission was obtained, and written informed consent will be secured. Findings will be disseminated through peer-reviewed publications, conferences and participant summaries.

**Trial registration number:** PACTR202610619642032 (Pan African Clinical Trials Registry; registered on 13 October 2026).

**Funding:** This study received no specific grant and is self-funded by the authors.

**Strengths and limitations of this study:**

1. This four-arm randomised controlled trial will compare Pilates, cognitive behavioural therapy (CBT), the two combined at the same total contact time, and a usual-activity control, allowing the individual and combined effects of the interventions to be evaluated.
2. Serum cortisol, an objective physiological outcome, will be measured at baseline, week 3 and week 6 under standardised collection conditions and complemented by standardised self-report questionnaires (PSS-10, ASS and DASS-21) and resting heart rate and blood pressure.
3. The biochemist analysing serum cortisol and the statistical analyst will be blinded to group allocation.
4. Participants, intervention facilitators and the outcome assessor cannot be blinded; the usual-activity control is not attention-matched, and self-reported perceived stress may be affected by recall and social desirability bias.

## INTRODUCTION

Stress is a physiological response through which the body adapts to internal or external demands that challenge its equilibrium [1,2]. This response involves coordinated activation of the hypothalamic–pituitary–adrenal (HPA) axis and the autonomic nervous system, resulting in neuroendocrine and cardiovascular changes that facilitate adaptation to stressors [2,3]. Activation of the HPA axis stimulates the secretion of cortisol, a glucocorticoid hormone involved in metabolic regulation and the body’s adaptation to physiological demands [3]. Autonomic activation may also produce changes in cardiovascular activity, including heart rate and blood pressure [2,3]. Although these responses are essential for short-term adaptation, prolonged or recurrent activation of stress-response pathways may contribute to physiological dysregulation and adverse health outcomes [1,3]. University students are exposed to potential stressors such as academic workload, examinations, financial pressures and interpersonal demands. The relevance of stress in this population is reflected in a systematic review and meta-analysis that estimated the pooled prevalence of perceived stress among university students in Africa at 64.72% [4]. Similarly, a Nigerian study involving 471 undergraduate students reported moderate stress in 62.0% and high stress in 24.4% of participants, although these findings were obtained during the COVID-19 pandemic [5]. While perceived stress does not directly measure physiological stress responses, these findings highlight the importance of investigating how stress-management approaches may influence the body’s response to stressors among university students.

Non-pharmacological interventions have received increasing attention as approaches to stress management, with potential implications for physiological stress regulation. A meta-analysis of interventions to reduce stress in university students found that a range of approaches can reduce psychological distress and, in some studies, cortisol [6]. A systematic review and meta-analysis of interventions among university students in low- and middle-income countries included 28 randomised controlled trials and reported an overall reduction in students’ stress levels following intervention. However, substantial heterogeneity and methodological limitations, including small sample sizes and high risk of bias in several studies, affected the strength of the evidence [7]. Furthermore, improvements in self-reported stress do not necessarily demonstrate corresponding changes in biological stress responses. Consequently, evaluating interventions using physiological biomarkers alongside self-reported measures may provide a broader understanding of their effects.

Pilates is a mind–body exercise approach that incorporates controlled movement, breathing, concentration, muscular conditioning and postural control. Through physical activity, breathing regulation and attentional focus, Pilates may influence physiological processes involved in stress regulation. Previous research has examined its effects on psychological and psychosocial outcomes. A meta-analysis of controlled trials by Fleming and Herring reported beneficial effects of Pilates on mental health outcomes, particularly anxiety and depressive symptoms, although the evidence was based on a relatively small number of studies [8]. A more recent systematic review and meta-analysis of 32 trials reported heterogeneous effects of Pilates-based exercise on mental health, psychological well-being and quality of life, with variations in the consistency of findings across outcomes [9]. Evidence on cortisol is sparse: a small, randomised study of 22 sedentary women in Iran reported lower serum cortisol and perceived stress after eight weeks of Pilates, but it did not involve university students and its sample was limited [10].

Although Pilates is generally used as a physical exercise intervention, potential exercise-related adverse effects warrant consideration. These may include transient muscle soreness, musculoskeletal discomfort and exercise-related pain. A randomised clinical trial involving 32 sedentary young women investigated adverse events during an eight-week Pilates programme and reported exercise-related pain and discomfort. Fewer adverse events were reported in the programme incorporating stretching than in the programme without stretching, although the difference was not statistically significant [11]. However, evidence on adverse events in Pilates research remains limited, and findings from specific exercise protocols cannot necessarily be generalised to all Pilates interventions. Overall, existing studies provide evidence of potential psychological and physical benefits but do not adequately establish whether Pilates produces measurable changes in physiological stress biomarkers, particularly serum cortisol, among university students. Its potential effects on biological stress regulation therefore remain an important area for investigation.

Cognitive Behavioural Therapy (CBT) is a structured intervention that seeks to modify patterns of thinking and behaviour associated with individuals’ responses to challenging situations. Through cognitive restructuring, behavioural strategies and the development of coping skills, CBT may influence how individuals appraise and respond to stressors, potentially affecting the activation and regulation of physiological stress-response systems. In a randomised trial of 28 students preparing for an important examination, a four-session cognitive-behavioural stress management programme reduced anxiety and somatic symptoms and was associated with differences in cortisol awakening responses on the day of the examination, whereas short circadian cortisol profiles did not differ between groups [12]. Evidence syntheses have reported beneficial effects of psychological interventions on selected mental health outcomes among university students, although the strength and certainty of evidence vary across intervention types and outcomes [13,14]. An umbrella review of psychosocial interventions among university students also identified evidence supporting some cognitive-based interventions, while highlighting limitations in the certainty and methodological quality of the available evidence [14].

Despite its established therapeutic applications, CBT is not necessarily free of adverse effects. Some participants may experience temporary psychological discomfort or worsening of symptoms during psychological treatment. A systematic review of psychotherapy study protocols identified inconsistencies in how adverse events were defined and assessed, with adverse events defined less consistently than serious adverse events [15]. These findings highlight the importance of considering both the potential benefits and tolerability of psychological interventions. Furthermore, evidence of improvements in psychological outcomes does not necessarily establish corresponding changes in physiological stress regulation. Cortisol has itself been examined as a predictor of response to psychological therapy in depressive disorders, with higher pre-treatment levels associated with poorer outcomes [16], which underlines the relevance of HPA-axis function to therapy research. The potential effects of CBT on biological indicators of stress, including cortisol, therefore require further investigation.

Cortisol is an important biomarker of HPA-axis activity and provides an objective measure of one component of the physiological stress response. Its secretion follows a pronounced circadian rhythm, with high levels on waking, a further rise in the first 30–40 minutes after waking, and a decline across the day [17]. It is also influenced by other physiological and behavioural factors, making standardised collection conditions important when evaluating intervention-related changes [18,19]. A systematic review and meta-analysis of 58 studies involving 3,508 participants found an overall favourable effect of stress-management interventions on cortisol levels. However, the pooled effects for broad categories of mind–body therapies and talking therapies were relatively small and not statistically significant, indicating uncertainty about the physiological effects of these intervention approaches [20]. Reviews of mindfulness and meditation-based interventions have likewise reported beneficial effects on cortisol in healthy adults and at-risk samples, although the number of trials in healthy adults was small [21,22]. These findings are relevant to the present study because Pilates and CBT represent different approaches that may influence stress regulation through physical and cognitive-behavioural pathways, respectively. Their combined application may potentially address complementary aspects of the stress response, although whether this produces greater physiological effects than either intervention alone remains uncertain. The Perceived Stress Scale-10 (PSS-10), developed by Cohen and colleagues, provides a complementary assessment of individuals’ subjective appraisal of stress [23]; its psychometric properties have been supported in African university students [24], and it has been used among Nigerian undergraduates [5]. Assessing serum cortisol alongside perceived stress may therefore help establish whether changes in the biological stress response occur alongside changes in participants’ perceived stress.

Despite increasing research on non-pharmacological stress-management interventions, important evidence gaps remain. Existing reviews have examined Pilates and psychological interventions largely in relation to mental health and psychosocial outcomes [8,9,13,14], while evidence concerning their effects on cortisol remains less conclusive [10,12,20]. In particular, direct comparative evidence evaluating Pilates, CBT, and their combined application using an objective physiological outcome is limited. It is therefore unclear whether either intervention independently produces measurable changes in cortisol or whether combining them offers additional physiological benefits. Furthermore, evidence from Nigerian university settings remains limited [4,5], underscoring the need for contextually relevant research. In addition to evaluating intervention effects, considering their tolerability and potential adverse effects is important for informing their application in university populations. Addressing these uncertainties may help inform the selection and integration of non-pharmacological approaches to stress management.

This study will compare the effects of Pilates, CBT and their combined application on serum cortisol levels among undergraduate students at Evangel University, Nigeria, using a four-arm, parallel-group randomised controlled trial. Participants will be allocated to Pilates, CBT, combined Pilates and CBT, or a control group over a six-week intervention period. Serum cortisol will be measured at baseline, week 3 and week 6, with week 6 specified as the primary endpoint and week 3 as an intermediate assessment. Perceived stress, academic stress, depression, anxiety and stress symptoms, resting heart rate and resting blood pressure will be assessed at baseline and week 6. By examining the individual and combined effects of these interventions against a control condition, the study will contribute evidence on their comparative effects on physiological stress responses and perceived stress among undergraduate students.

### Aim and specific objectives

The aim is to compare the effects of Pilates, cognitive behavioural therapy (CBT) and their combination on serum cortisol and perceived stress among undergraduates of Evangel University, Nigeria.

The primary objective is to estimate the differences in serum cortisol concentrations at week 6 between each active intervention group (Pilates, CBT and combined Pilates and CBT) and the usual-activity control group, adjusted for baseline cortisol concentrations.

### The secondary objectives are to

1. Describe and compare serum cortisol concentrations at week 3 across the four study groups to assess the intermediate cortisol response to the interventions.
2. Compare week-6 serum cortisol concentrations between the active intervention groups.
3. Compare the four groups at week 6 on perceived stress (PSS-10), academic stress (ASS), depression, anxiety and stress symptoms (DASS-21), resting heart rate and resting blood pressure.

The safety objective is to record the nature, severity and relatedness of adverse events in all four groups throughout the study.

## METHODS AND ANALYSIS

### Patient and public involvement

Students raised concerns about academic stress with the principal investigator during classes and student meetings, and these discussions shaped the research question. No formal patient and public involvement framework or student advisory group was used, and students were not involved in designing the interventions, choosing outcomes, assessing participant burden or planning recruitment. An undergraduate member of the research team took part as a researcher, not as a public contributor. A plain-language summary of the findings will be shared with participants.

### Trial design

This is a four-arm, parallel-group, superiority randomised controlled trial with 1:1:1:1 allocation to Pilates, CBT, combined Pilates and CBT, or usual activity (control group). The intervention period is six weeks. The protocol follows the SPIRIT 2025 statement [29] (checklist in online supplemental file 1), and the trial will be reported according to CONSORT 2025. The trial was registered with the Pan African Clinical Trials Registry on 13 October 2026 (PACTR202610619642032; https://pactr.samrc.ac.za/TrialDisplay.aspx?TrialID=43893).

### Study setting

The trial will take place at Evangel University, Okpoto, Ebonyi State, Nigeria. The University is a private faith-based university with a multidisciplinary undergraduate population enrolled across its Colleges of Health Sciences, Science, Management Sciences, and Arts and Social Sciences, offering an appropriate academic setting for recruiting undergraduate students from diverse programmes of study. Sessions will be held in the university gymnasium and halls, and assessments and blood collection will take place in a designated private room. Serum cortisol will be analysed at Genbuk Biomedical Laboratory at Abakaliki, Ebonyi State, Nigeria, a registered laboratory that runs internal quality control and has externally certified quality assurance.

### Eligibility criteria

Participants will be eligible if they:

1. Are registered undergraduate students of Evangel University, Okpoto.
2. Are aged 18–30 years.
3. Provide written informed consent.
4. Are willing and available to participate throughout the six-week intervention period.
5. Have moderate-to-high perceived stress, defined operationally as a PSS-10 total score of ≥14 [24,25]. For descriptive interpretation, scores of 14–26 will be classified as moderate and 27–40 as high perceived stress. These categories represent conventional interpretive bands rather than validated diagnostic cut-offs, as the PSS-10 has no established diagnostic thresholds [24,25].
6. Have no medical condition or physical limitation that would make participation in moderate-intensity mat-based Pilates unsafe. Eligibility will be assessed using the PAR-Q, with all seven questions required to be answered ‘No’ for initial clearance. Participants answering ‘Yes’ to any question will require further medical assessment and clearance before enrolment; those not medically cleared will be excluded.
7. Have not participated in regular Pilates exercise or received formal CBT within the preceding six months.

**Participants will be excluded if they:**

1. Are currently pregnant at the time of enrolment.
2. Have undergone major orthopaedic or musculoskeletal surgery within the preceding six months.
3. Have an acute musculoskeletal injury, recent fracture, severe degenerative musculoskeletal condition, severe vertigo or marked postural instability that may interfere with safe exercise participation.
4. Have a diagnosed cardiovascular, metabolic, autoimmune, endocrine, neurological or malignant condition that may substantially influence cortisol concentrations or exercise safety.
5. Are currently receiving psychopharmacological treatment, including antidepressants, anxiolytics, antipsychotics or mood stabilisers.
6. Have a diagnosed psychiatric disorder requiring ongoing specialist treatment, including major depressive disorder, bipolar disorder, schizophrenia or another psychotic disorder.
7. Are currently participating in another structured stress-management, psychotherapy or exercise programme.
8. Current medication use, including hormonal contraceptives, will be recorded at baseline and updated at each cortisol assessment. For hormonal contraceptives, the formulation, route of administration and duration of use will be documented where available.
9. Decline venous blood collection or are unwilling to comply with the study procedures.

The Physical Activity Readiness Questionnaire (PAR-Q) will be used to screen for contraindications to exercise. Students who need further medical assessment will not start the intervention until a clinician confirms that they can exercise safely. PSS-10 scores will be used for eligibility only, not for diagnosis.

### Intervention facilitators

Pilates sessions will be delivered by a physiotherapist with training and at least two years of experience in mat-based Pilates instruction. CBT sessions will be delivered by a licensed clinical psychologist with seven years of experience in delivering group CBT. The same two facilitators will deliver all sessions. Because the trial has one site, no separate site eligibility criteria apply.

### Recruitment

Students will be recruited by volunteer (convenience) sampling through announcements at university notice boards and in classes, and through posters on campus. To reduce any sense of obligation, announcements and consent will be handled by team members who do not teach or assess the students concerned. We expect to screen about 70 students to enrol 60.

Interested students will receive written study information and may join a WhatsApp group used only for communication. Each student will then attend an individual orientation covering the study aims, procedures, risks, confidentiality and the right to withdraw without academic penalty. Orientation is individual to limit contact between participants before allocation, and details of the interventions will be given only after randomisation.

Written informed consent will be obtained before any screening questionnaire is completed. Consenting students will then complete the socio-demographic and health questionnaire, the PSS-10 and the PAR-Q. Eligible students will complete the baseline assessment before randomisation. Screening data from ineligible students will be kept only as anonymous counts for the CONSORT flow diagram.

### Sample size

The sample size was calculated in G*Power (version 3.1.9.7) for a repeated-measures ANOVA within–between interaction (four groups, three time points), assuming an effect size of f=0.50, α=0.05, 80% power, a correlation of 0.50 between repeated measures and a non-sphericity correction of 0.50. This gave 52 participants (actual power 80.6%). Allowing for 10% attrition and equal group sizes, 60 participants will be recruited (15 per group). The calculation applies to the overall group-by-time effect, so comparisons between pairs of groups will have less power and will be reported as estimates with 95% confidence intervals.

### Assignment of interventions

#### Sequence generation, allocation concealment, and implementation

Randomisation will be conducted in a single session after all 60 eligible participants have been recruited, provided informed consent and completed baseline assessments. Restricted randomisation using a fixed-quota manual lottery (15 participants per group), without permuted blocks or stratification, will allocate participants equally to the four study groups (1:1:1:1).

Sixty identical folded slips, comprising 15 slips for each of four allocation labels (A–D), will be placed in an opaque container and thoroughly mixed. All participants will be invited to a scheduled randomisation meeting, where each participant will independently draw one slip without replacement. The draw will be conducted in the presence of an independent staff member who is not involved in recruitment, outcome assessment or intervention delivery. The slips will be identical in appearance, and participants will draw them individually. The witnessing staff member will record each participant’s code, allocation label and date in a sequential allocation log and sign the record.

After all 60 participants have received their allocation labels, a second lottery will be conducted to randomly assign the four study interventions (Pilates, CBT, combined Pilates and CBT, and usual-activity control) to labels A–D. Four identical folded slips, each bearing the name of one intervention, will be placed in a separate opaque container, mixed thoroughly and drawn sequentially without replacement. The interventions will be assigned to labels A, B, C and D in the order drawn. The final mapping will be documented by the independent witnessing staff member before intervention delivery begins.

The intervention facilitators and outcome assessors will be informed of group assignments as required for study implementation. Allocation will therefore not be concealed from participants, intervention facilitators or outcome assessors.

#### Blinding

Participants, facilitators and the team member who collects blood and administers the questionnaires will know group allocation. The laboratory analyst will receive coded samples, and the statistician will receive a dataset with groups coded A to D, so both will be blind to allocation. Allocation will be revealed to either of them only to manage a serious safety event or resolve a laboratory or data error; any such unblinding will be authorised by the principal investigator and recorded with the reason and date. Group codes will be revealed after the primary analysis is complete.

#### Interventions and comparator

All interventions will run for six weeks and are delivered in groups at the university, with up to 15 participants per session. Session plans for both interventions will be provided to the participants. Attendance will be recorded at every session.

#### Pilates group

Participants allocated to the Pilates group will attend supervised mat-based Pilates twice weekly for six weeks (12 sessions of 45–60 minutes), led by the physiotherapist. Exercises will use body weight only, without reformers or other Pilates equipment.

The programme will incorporate the fundamental principles of Pilates, including concentration, breathing, control, precision, centring and flow of movement. Exercises will focus on core stabilisation, postural alignment, flexibility, balance, muscular endurance and body awareness.

#### Each session will comprise three phases

1. Warm-up (5–10 minutes): breathing exercises, gentle mobility activities and stretching to prepare participants for the main exercise component.
2. Main Pilates component (30–40 minutes): progressive mat-based exercises focusing on core stability, spinal mobility, postural control, flexibility, balance and coordinated trunk and limb movement, with emphasis on controlled breathing and movement.
3. Cool-down (5–10 minutes): gentle stretching, relaxation and breathing exercises to promote recovery.

Exercises will be adapted to each participant’s ability and progressively advanced over the six-week intervention period. Progression will be guided by the Borg Rating of Perceived Exertion (RPE) scale (6– 20). When a participant reports an RPE below 11 at two consecutive sessions, while maintaining correct exercise technique and experiencing no undue discomfort, the exercise will be progressed at the subsequent session by increasing the number of repetitions or advancing to a more challenging exercise variation. Exercises will be maintained at the current level when the reported RPE is within the target range of 11–13. Where RPE exceeds 13, or the participant experiences difficulty maintaining correct technique or develops discomfort, the exercise difficulty or number of repetitions will be reduced accordingly. Progression will be individualised and supervised by the physiotherapist.

#### Cognitive Behavioural Therapy group

Participants allocated to the CBT group will attend a manualised group CBT programme twice weekly for six weeks (12 sessions of 45–60 minutes), led by the clinical psychologist. The programme was adapted from Eneogu et al., 2024 [30] and Sustrami et al., 2026 [31].

The intervention will focus on understanding the relationship between thoughts, emotions, behaviours and physiological responses to stress. Participants will be guided to identify unhelpful automatic thoughts, recognise cognitive distortions, develop adaptive coping strategies and apply these skills to academic and personal stressors.

The programme will incorporate psychoeducation, cognitive restructuring, problem-solving, behavioural activation, relaxation techniques, goal setting, stress-management strategies and coping-skills development.

Each session will comprise three phases:

1. Introductory and review phase: review of previous sessions, discussion of participants’ experiences and consideration of challenges encountered when applying previously learned skills.
2. Skills acquisition and practice phase: guided discussions, cognitive exercises, role-playing, problem-solving activities and practice of relevant CBT techniques.
3. Summary and homework phase: consolidation of the session’s key concepts and assignment of structured activities to encourage application of CBT skills between sessions.

The programme will progress from understanding stress and identifying unhelpful thoughts and behaviours in the early sessions to cognitive restructuring, problem-solving and coping skills in the intermediate sessions. Later sessions will focus on behavioural change, relapse prevention, resilience and maintenance of adaptive coping strategies. Participants will be encouraged to complete structured homework and self-monitoring exercises between sessions.

#### Combined Pilates and CBT group

Participants will attend one Pilates session and one CBT session each week for six weeks (12 sessions of 45–60 minutes), delivered by the same facilitators and following the same content, structure and progression as the single-intervention groups.

Total contact time therefore matches the single-intervention groups (Figure 1), but each component is delivered at half the frequency. This arm compares a mixed programme with single interventions at equal contact time; it is not a factorial comparison and cannot show whether adding one intervention to the other improves outcomes.

**Figure 1.**
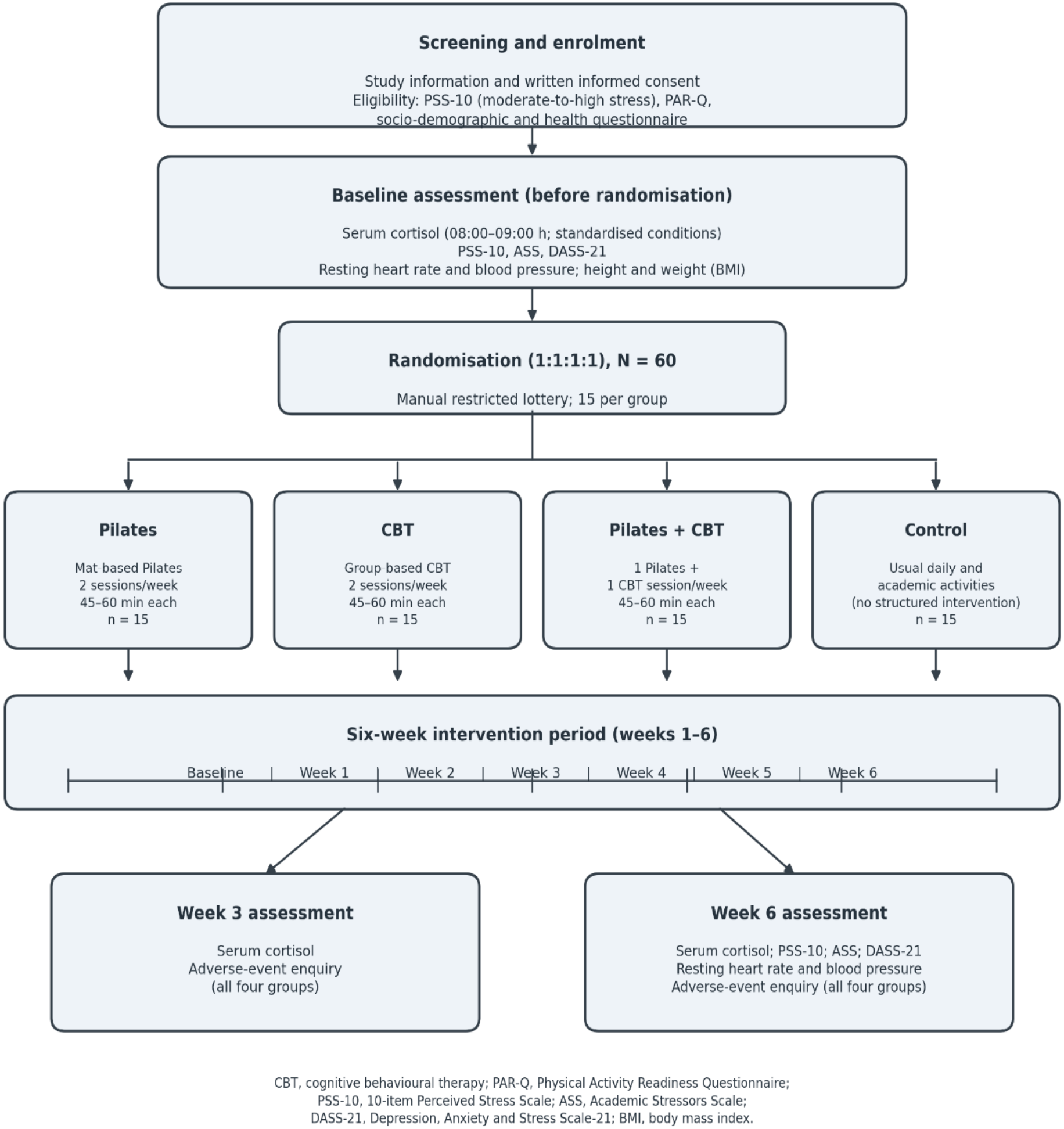
Schematic diagram of the participant timeline: enrolment, randomisation, interventions and assessments. CBT, cognitive behavioural therapy; PAR-Q, Physical Activity Readiness Questionnaire; PSS-10, 10-item Perceived Stress Scale; ASS, Academic Stressors Scale; DASS-21, Depression, Anxiety and Stress Scale-21; BMI, body mass index. Attendance and adverse events will be recorded at every intervention session in the intervention groups; control participants will be asked about adverse events during the week 3 and week 6 assessment visits.

#### Comparator: usual-activity control

Control participants will continue their usual activities and will be asked not to join other structured stress-management, Pilates or CBT programmes during the six weeks. The control is not attention-matched, so differences between groups may partly reflect contact time, group interaction and expectations rather than the specific content of Pilates or CBT.

Control participants will complete the same assessments and will be reminded of their appointments. After the week-6 assessment, they will be offered the Pilates and CBT session materials / a shortened programme.

#### Adherence and fidelity

Attendance will be recorded at every scheduled intervention session. Participants will receive reminders through telephone calls, text messages or WhatsApp, and individuals who miss sessions will be contacted and encouraged to attend subsequent sessions. Intervention sessions will be scheduled to minimise disruption to academic activities.

Adherence will be calculated as the percentage of scheduled sessions attended. Participants attending at least 80% of their allocated intervention sessions will be classified as adherent for the per-protocol sensitivity analysis. For participants in the combined group, attendance will be recorded separately for Pilates and CBT.

Facilitators will follow standardised session plans and complete a fidelity checklist after each session, recording attendance, content delivered, modifications and problems. A team member will observe a random 20% of sessions using the same checklist.

#### Criteria for modifying or discontinuing interventions

An individual session will be paused or modified if a participant reports pain, dizziness, unusual breathlessness, marked fatigue, psychological distress or another symptom that raises safety concerns. The relevant facilitator will stop the activity, assess the participant within their competence and notify the principal investigator, and the participant may resume only when considered appropriate and willing to do so. An intervention may be discontinued for an individual participant at the participant’s request, or where the principal investigator, in consultation with the relevant facilitator and, where necessary, healthcare personnel, considers continued participation unsafe. Decisions and their reasons will be documented. Participants who discontinue an intervention will remain in outcome follow-up if they continue to consent.

#### Concomitant care

Participants will be asked to maintain their usual daily activities and to inform the research team of any new medication, counselling, psychotherapy, structured exercise or stress-management programme started during the trial. Usual healthcare will not be withheld. Starting another structured Pilates, CBT or stress-management programme during the six-week intervention period will be discouraged because it may influence the study outcomes; any such use will be documented and considered when the results are interpreted.

### Outcomes

#### Primary outcome: serum cortisol concentration

The primary outcome will be serum cortisol (nmol/L) at week 6. The analysis metric is the between-group difference in week-6 cortisol, adjusted for baseline, estimated from a linear mixed-effects model that uses cortisol at baseline, week 3 and week 6. Values will be summarised by group and time point as mean (SD), or median (IQR) if skewed.

A trained team member will collect 5–10 mL of venous blood under aseptic conditions between 08:00 and 09:00 hours at each visit, after the participant has sat quietly for 15 minutes. At each draw, the team will record the collection time, waking time, hours of sleep the previous night, adherence to the pre-assessment instructions, current medication (including hormonal contraceptives) and, for female participants, the first day of the last menstrual period. Visits that fall in examination weeks will be noted.

Participants will receive standardised pre-assessment instructions. They will be asked to fast overnight for approximately 8–12 hours, avoid vigorous physical activity for 24 hours before assessment, avoid caffeine-containing beverages for at least 12 hours, and avoid alcohol and nicotine exposure for at least 24 hours before blood collection. These instructions will be applied consistently at each assessment.

Blood will be collected in the same type of serum separator tube at every visit, centrifuged at 2,000 × g for 10 minutes, and the serum divided into aliquots and stored at −80°C. All samples will be analysed in one batch after the final visit, so that each participant’s three samples are measured in the same run. Repeated freeze–thaw cycles will be avoided.

Cortisol will be measured with the Anbio Cor Rapid Test Kit (catalogue no. A02018007; Anbio Biotechnology Limited, Xiamen, China), a fluorescence immunoassay read on the Anbio FIA Meter, following the manufacturer’s instructions. The manufacturer reports a limit of detection of 3 nmol/L, a limit of quantitation of 5 nmol/L, a measuring range of 5–2,000 nmol/L, and intra- and inter-batch coefficients of variation of 8.27–10.56% and 9.53–10.00%, respectively. Samples will carry participant codes only.

#### Secondary outcome: perceived stress

Perceived stress will be assessed using the 10-item Perceived Stress Scale (PSS-10), developed by Cohen, Kamarck and Mermelstein (1983). The instrument assesses the extent to which respondents perceive their lives as unpredictable, uncontrollable and overwhelming during the preceding month.

The Perceived Stress Scale-10 (PSS-10) will be administered in accordance with the applicable licensing conditions of Mapi Research Trust (MRT), Lyon, France. The full instrument is not reproduced in the supplementary materials. Information on obtaining the instrument and permission for its use is available through the MRT ePROVIDE platform (https://eprovide.mapi-trust.org/).

Each item is scored on a five-point Likert scale ranging from 0 (’Never’) to 4 (’Very often’). Positively worded items are reverse-scored, and the item scores are summed to produce a total score ranging from 0 to 40. Higher scores indicate greater perceived stress.

The PSS-10 will be completed at baseline and week 6. If the screening PSS-10 is completed within 7 days before randomisation, it will also serve as the baseline measure. Scores will not be interpreted as a diagnosis.

#### Secondary outcome: academic stress

Academic stress will be assessed using the 21-item Academic Stressors Scale (ASS) [28] (Appendix 1). The scale measures stress arising from four sources: parent-related (items 1–6), self-imposed (items 7– 11), peer-related (items 12–16) and teacher-related stressors (items 17–21). Respondents rate the extent to which each situation has caused them stress during the preceding two weeks on a five-point scale ranging from 0 (’did not cause me stress’) to 4 (’severe stress that I cannot bear’). Subscale scores are calculated by summing the relevant items (parent-related 0–24; self-imposed 0–20; peer-related 0–20; teacher-related 0–20), and the total score is the sum of all 21 items (0–84), with higher scores indicating greater reported academic stress. The ASS will be self-completed at baseline and week 6 and will not be used for diagnostic purposes.

The ASS was developed and validated among Chinese secondary school students, where it demonstrated a four-factor structure, good internal consistency and criterion validity [28]. However, the applicability of some parent-related and teacher-related items to university students may be limited, and the instrument has not, to our knowledge, been validated among Nigerian university students. Accordingly, the ASS will be used as an exploratory measure of perceived academic stressors rather than as a validated measure for this population. Total and subscale scores will be interpreted cautiously, and internal consistency will be assessed and reported for the study sample. Findings from this measure will be considered exploratory.

#### Secondary outcome: depression, anxiety and stress symptoms

Depression, anxiety and stress symptoms will be assessed using the 21-item Depression, Anxiety and Stress Scale (DASS-21) [27] (Appendix 2). The scale comprises three seven-item subscales (depression, anxiety and stress). Respondents rate how much each statement applied to them over the past week on a four-point scale from 0 (’did not apply to me at all’) to 3 (’applied to me very much, or most of the time’). Subscale scores are obtained by summing the relevant items and multiplying by two, giving a score from 0 to 42 for each subscale, with higher scores indicating greater symptom severity. The DASS-21 will be self-completed at baseline and week 6 and will not be used to diagnose a mental health disorder.

#### Secondary outcome: resting heart rate and blood pressure

Resting heart rate (pulse rate), in beats per minute (bpm), and resting systolic and diastolic blood pressure (SBP and DBP), in mmHg, will be measured at baseline and week 6 by a trained member of the research team using an automated upper-arm digital sphygmomanometer (OMRON M3 Comfort). Measurements will be obtained after participants have rested quietly in a seated position for 5 minutes, with their backs supported, feet flat on the floor, legs uncrossed, and the measurement arm supported at heart level. Three consecutive blood pressure readings will be taken at 1–2-minute intervals, and the mean of the three readings will be calculated and recorded as the participant’s SBP and DBP. Heart rate will also be recorded in beats per minute.

#### Other measures

A researcher-developed questionnaire will be used to collect participants’ socio-demographic, health and lifestyle information. Variables will include age, sex, marital status, faculty, department, academic level, residence, height, weight, previous Pilates experience, current exercise participation, relevant medical conditions and medication use.

Height will be measured in centimetres and weight in kilograms using appropriate calibrated equipment. Body mass index (BMI) will be calculated as weight in kilograms divided by height in metres squared.

### Harms

An adverse event will be defined as any untoward physical or psychological occurrence during the study, irrespective of whether it is considered related to an intervention. Events of particular interest will be muscle soreness, musculoskeletal pain or discomfort, dizziness, fatigue, falls, headache, sleep disturbance, anxiety, emotional distress, worsening psychological symptoms and venepuncture-related complications. A serious adverse event will be defined as death, a life-threatening event, hospitalisation or prolongation of hospitalisation, persistent or significant disability or incapacity, or another medically important event requiring urgent intervention. These definitions will apply to participants in all four groups, including the control group.

Harms will be assessed both systematically and non-systematically. Facilitators will enquire about adverse events at every intervention session, and control participants will be asked about events at the scheduled week 3 and week 6 assessment visits. Participants will also be encouraged to report new or worsening symptoms at any time.

Psychological distress will be managed under a distress protocol. Participants who score in the extremely severe range on any DASS-21 subscale, or who disclose thoughts of self-harm at any point, will be seen by the clinical psychologist within 24 hours and referred to David Umahi Federal University Teaching Hospital, Uburu, Ebonyi State. They may continue in the trial if they and the psychologist agree.

For each event, the research team will document its nature, onset, duration, severity, management and outcome. Severity will be categorised as mild, moderate or severe and distinguished from seriousness. The possible relationship to the intervention will be judged, on the basis of timing and clinical plausibility, as unrelated, unlikely, possibly, probably or definitely related. Events will be reported to the principal investigator; serious or otherwise reportable events will be escalated promptly and reported to the research ethics committee in accordance with its requirements.

### Participant timeline

Table 1 shows the schedule of enrolment, interventions and assessments, and Figure 1 shows the participant flow. Cortisol will be measured at baseline, week 3 and week 6; all other outcomes at baseline and week 6.

**Table 1.** Schedule of enrolment, interventions and assessments.

| **Study procedure<br>or outcome** | **Screening/<br>enrolment** | **Baseline** | **Intervention<br>period (weeks 1–6)** | **Week 3** | **Week 6** |
|---|---|---|---|---|---|
| Study information and informed consent | ⍰ | — | — | — | — |
| Eligibility screening and PAR-Q | ⍰ | — | — | — | — |
| Socio-demographic and health information | ⍰ | ⍰ | — | — | — |
| Randomisation | — | ⍰ | — | — | — |
| Serum cortisol | — | ⍰ | — | ⍰ | ⍰ |
| PSS-10 | ⍰* | ⍰ | — | — | ⍰ |
| ASS | — | ⍰ | — | — | ⍰ |
| DASS-21 | — | ⍰ | — | — | ⍰ |
| Resting heart rate and blood pressure | — | ⍰ | — | — | ⍰ |
| Pilates intervention | — | — | Twice weekly in Pilates-only group; once weekly in combined group | Ongoing | Ongoing |
| CBT intervention | — | — | Twice weekly in CBT-only group; once weekly in combined group | Ongoing | Ongoing |
| Attendance and adherence monitoring | — | — | At every intervention session | Ongoing | Ongoing |
| Adverse-event monitoring | — | — | At every intervention session | Assessment visit | Assessment visit |

The original English version of the PSS-10 will be used. Participants will complete the questionnaire themselves, and it will not be read aloud by the research team. The same version and self-administration procedure will be used at screening, baseline and week 6, as applicable. *The PSS-10 completed at screening will also serve as the baseline measure if it is completed before randomisation. The Academic Stressors Scale (ASS) and Depression Anxiety Stress Scales-21 (DASS-21) will be self-administered in English at baseline and week 6 under standardised conditions.

### Data collection and retention

Assessments will follow Table 1 and the procedures described above. The data collectors will be trained professionals skilled in venepuncture, blood pressure measurement and questionnaire administration.

### Participant retention and follow-up

Participants will receive reminders about sessions and assessment visits by telephone, text message or WhatsApp. When a participant misses a session or assessment, a team member will contact them to establish the reason and, where feasible, arrange a make-up session within the same week; make-up sessions will not extend the six-week period. Participants who stop or deviate from their allocated intervention will be invited to complete all remaining scheduled outcome assessments unless they withdraw consent. Data collected before withdrawal will be retained and analysed in line with the consent given, and reasons for missed visits, discontinuation and withdrawal will be recorded.

### Data management and confidentiality

Each participant will be assigned a unique identification code, which will be used on questionnaires, laboratory samples and study records. Names and other direct identifiers will not be included in the analytical dataset. The document linking participants’ identities to their codes will be stored separately and securely and will be accessible only to the principal investigator and one designated team member.

Data from completed questionnaires and laboratory records will be entered into an electronic dataset by an authorised research team member, whose identity will be recorded in the delegation and data-management records. Entries will be checked against the source questionnaires and laboratory records. Range and consistency checks will be used to identify missing, out-of-range or implausible values, and discrepancies will be checked against source records and corrected where appropriate. A designated member of the research team will code the dataset in SPSS before it is transferred to the statistical analyst, and the code key will be retained separately by the principal investigator and that team member.

Paper records will be kept in a locked cabinet accessible only to authorised research staff. Electronic data will be stored on password-protected devices, with backups on an external hard drive and in a password-protected Google Drive folder that holds coded data only, in line with the Nigeria Data Protection Act 2023. Study data will be retained in accordance with institutional and research ethics requirements, after which electronic records will be securely deleted and paper records destroyed.

### Statistical methods

Analyses will use IBM SPSS Statistics version 27. Descriptive statistics will summarise participant characteristics and outcome measures. Continuous variables will be presented as means and standard deviations where approximately normally distributed, or medians and interquartile ranges where distributions are skewed. Categorical variables will be presented as frequencies and percentages.

### Primary analysis

All randomised participants will be analysed in the groups to which they were allocated (intention-to-treat). Serum cortisol concentrations at baseline, week 3 and week 6 will be analysed using a constrained longitudinal linear mixed-effects model, with time treated as a categorical variable, a group-by-time interaction and baseline means constrained to be equal across groups. A random intercept will be included for each participant to account for within-participant correlations. The model will be adjusted for sex and baseline body mass index (BMI), specified a priori as covariates. The primary estimates will be the differences in mean serum cortisol concentrations at week 6 between each active intervention group and the usual-activity control group, with corresponding 95% confidence intervals. Intervention sessions may be delivered in up to two classes per intervention arm, depending on participant numbers. Given the small number of classes, class-level clustering will not be modelled separately; potential clustering arising from group-based delivery will be acknowledged as a limitation.

Holm’s method will be used to adjust p-values for the three comparisons with the control group. Comparisons between active groups at week 6, and all comparisons at week 3, will be reported with unadjusted 95% confidence intervals and treated as exploratory.

The distribution of serum cortisol values will be examined using histograms, Q-Q plots and appropriate descriptive statistics. If substantial positive skewness is observed, a logarithmic transformation or another appropriate modelling approach will be considered. Model assumptions will be evaluated, and the selected model will be reported transparently.

### Secondary analyses

The secondary outcomes will be analysed at week 6 according to the intention-to-treat principle. For each outcome (PSS-10 total score, ASS total and subscale scores, DASS-21 depression, anxiety and stress subscale scores, resting heart rate, SBP and DBP), the between-group difference in the week-6 value will be estimated using a linear regression model adjusted for the corresponding baseline value. Scores will be summarised using means and standard deviations, or medians and interquartile ranges where appropriate, and adjusted between-group differences will be reported with 95% confidence intervals. The secondary outcomes are exploratory; no adjustment for multiplicity will be applied across them, and their results will be interpreted with caution.

Intervention adherence will be summarised using attendance proportions and the percentage of participants meeting the prespecified adherence threshold. Adverse events will be summarised descriptively by group, including their frequency, nature, severity and seriousness.

### Missing data and sensitivity analyses

Missing outcome data will be described by group and time point, with reasons where known. The mixed-effects model uses all available observations and assumes data are missing at random. If more than 10% of primary outcome data are missing, multiple imputations by chained equations will be used as a sensitivity analysis, as specified in the statistical analysis plan. Mean substitution and last observation carried forward will not be used. Further sensitivity analyses will (1) restrict to participants attending at least 80% of their allocated sessions (per protocol), (2) use complete cases, and (3) add time since waking and menstrual cycle phase as covariates.

Exploratory correlations between serum cortisol and PSS-10, ASS and DASS-21 scores will be examined using Pearson’s correlation coefficient where assumptions are met or Spearman’s rank correlation coefficient otherwise. No additional subgroup analyses are planned. Any further exploratory analyses will be identified as such and specified in the Statistical Analysis Plan. All statistical tests will be two-sided, with statistical significance set at p<0.05; interpretation will also consider effect estimates and their precision.

### Oversight and monitoring

#### Data monitoring committee

An independent data monitoring committee will not be established because of the small sample size, the six-week duration and the anticipated low risk of the behavioural interventions. This does not remove the investigators’ responsibility for safety oversight: the principal investigator and the relevant facilitators will monitor participant safety and adverse events throughout the trial.

#### Interim analysis and stopping guidelines

No interim analyses of efficacy and no formal statistical stopping boundaries are planned; the primary and secondary analyses will be conducted after completion of the intervention and the scheduled assessments. An intervention, or the trial, may nevertheless be paused or discontinued if a significant safety concern arises. The principal investigator, in consultation with the research team, will make this decision, document it and report it to the research ethics committee and institutional authorities as required.

#### Trial monitoring

The principal investigator, supported by designated research team members, will monitor the trial during intervention sessions and at scheduled assessment visits throughout the six-week study period. Checks cover consent documentation, eligibility, adherence to the approved protocol, intervention delivery, attendance, completeness of outcome assessments, blood-sample collection and handling, and adverse-event documentation. The principal investigator will review study records periodically, address deviations or data-quality concerns with the relevant team members, document corrective actions and escalate serious safety concerns to the appropriate healthcare service, institutional authority and research ethics committee as required. Independent external monitoring is not planned.

## Supporting information

Supplementary File 2. Academic Stressors Scale (ASS) and Depression Anxiety Stress Scales (DASS-21)

## ETHICS AND DISSEMINATION

### Research ethics approval

Ethical approval was obtained from the Molecular Pathology Institute Health Research Ethics Committee, Enugu, Nigeria (Approval No. 43893_40224_4737; 13 August 2026), and institutional permission was obtained from Evangel University, Okpoto, Ebonyi State, Nigeria.

### Protocol amendments

Proposed protocol amendments will be reviewed by the principal investigator and the relevant research team members. Substantive amendments will be submitted to the approving research ethics committee for approval before implementation and, where applicable, communicated to Evangel University management and updated in the PACTR record. An amendment needed immediately to eliminate an apparent hazard to participants may be implemented before approval but will be reported to the ethics committee as soon as possible. Approved changes will be communicated to affected team members and facilitators. Participants will be informed of changes that may affect their safety, rights or willingness to continue, and renewed consent will be obtained where required. Reasons for amendments, approvals and communications will be documented.

### Consent

Written informed consent will be obtained before any screening procedure by a trained research team member who is not involved in teaching or assessing the participants, in a private room at the university. Participants will receive the participant information sheet, have time to ask questions, and be told that declining or withdrawing will not affect their academic standing or access to university services. Signed consent forms will be stored separately from the coded dataset.

### Additional consent for ancillary use

No use of the serum samples or participant data beyond the objectives of this protocol is planned, so separate consent for ancillary use will not be sought. Remaining serum will be destroyed [within X months] after the cortisol assays are complete. Any future proposal to use stored samples or data will require ethical review and, where needed, additional consent.

### Confidentiality

Participants’ identities will be protected using unique study codes. Identifiable information will be stored separately from research data in secure, access-restricted locations, as described under data management, and findings will be reported without identifying participants.

### Risks, ancillary and post-trial care

The anticipated risk from the supervised mat-based Pilates programme is low because exercises will be performed without external weights or specialised equipment. Possible events nevertheless include transient muscle soreness, musculoskeletal discomfort, falls, psychological distress and venepuncture-related complications. The research team will work with the Evangel University Medical Centre to facilitate assessment and management of health concerns arising during the study. A participant with an injury or health concern will be assessed promptly, given appropriate first aid where indicated and referred to the Medical Centre or another suitable healthcare facility when further evaluation or treatment is required. Events will be documented and reported to the ethics committee in accordance with its requirements. No specific financial compensation arrangement for research-related injury has been established, and participants will be informed of this before giving consent. Participants who need further medical, physiotherapy or psychological support after the trial will be advised and referred to the Evangel University Health Service or another appropriate healthcare facility.

### Sponsor, trial coordination and oversight

The sponsor is the principal investigator, Chukwuenyegom Joseph Egbumike, of Evangel University, Ebonyi State, Nigeria. Evangel University, Okpoto Campus, Ebonyi State, Nigeria, will be the coordinating site. The trial will be coordinated by the principal investigator, who has overall responsibility for implementation, recruitment and follow-up, protocol compliance, data management, ethical and regulatory requirements, and reporting. Scientific oversight will be provided by the principal investigator with Ogochukwu Onyeso, Santeley Ebosele and Boniface Ukwah, who will advise on design, methods, intervention delivery and interpretation. No independent trial steering committee or data monitoring committee will be established. The study is self-funded by the authors. Evangel University will provide its gymnasium and halls in kind, and a co-author who is a medical laboratory scientist will provide access to a laboratory for the cortisol assays. The university will have no role in the design, conduct, analysis, interpretation or reporting of the study.

### Dissemination policy

Study findings will be disseminated through peer-reviewed journals, scientific conferences and academic channels within Evangel University. A plain-language summary will be made available to participants in an accessible format, directly or through an appropriate university communication channel. Findings will also be shared with relevant healthcare professionals, university stakeholders and other interested groups. A summary of trial results will be submitted to PACTR in accordance with registry requirements. Dissemination will protect participants’ confidentiality.

### Data availability statement

This protocol will be available as published. The statistical analysis plan will be deposited in the Dryad Digital Repository before the database is locked. Following publication of the main trial results, de-identified participant-level data, the data dictionary and analysis code will be deposited in the Dryad Digital Repository and made publicly available, subject to ethics approval, participant consent and applicable data protection requirements. Consent forms and other identifiable participant information will not be shared.

### Patient consent for publication

Not applicable.

### Ethics approval

Ethical approval was obtained from the Molecular Pathology Institute Health Research Ethics Committee, Enugu, Nigeria (Approval No. 43893_40224_4737; 13 August 2026), and institutional permission was obtained from Evangel University, Okpoto, Ebonyi State, Nigeria. Written informed consent will be obtained from all participants before enrolment.

## Acknowledgements

Sincere appreciation is extended to Chief and Mrs George, Rev. Dr Amaeze Augustine Amaeze (Head, Department of Physiotherapy, Evangel University, Okpoto, Ebonyi State, Nigeria), our research assistants, and participants.

## Authors’ contributions

Chukwuenyegom Egbumike conceived the study. Chukwuenyegom Egbumike, Fruitful Ngelale, and Ogochukwu Kelechi Onyeso developed the protocol and drafted the manuscript. Chukwuenyegom Egbumike, Ifeyinwa Maureen Okeke, Nelson Okebanama, Chukwuemeka Basil Udeh, Ikechukwu Charles Ezema, Santeley Ebosele, and Nwofoke Boniface Ukwah helped with the ethics application and clinical trial registration. Ifeyinwa Maureen Okeke, Nelson Okebanama, Chukwuemeka Basil Udeh, Ikechukwu Charles Ezema, Ogochukwu Onyeso, Santeley Ebosele, and Nwofoke Boniface Ukwah critically reviewed and revised the manuscript. All authors read and approved the final version of the protocol.

## References

1. McEwen BS. Protective and damaging effects of stress mediators. N Engl J Med. 1998;338(3):171–179. doi:10.1056/NEJM199801153380307.

2. Ulrich-Lai YM, Herman JP. Neural regulation of endocrine and autonomic stress responses. Nat Rev Neurosci. 2009;10(6):397–409. doi:10.1038/nrn2647.

3. Chrousos GP. Stress and disorders of the stress system. Nat Rev Endocrinol. 2009;5(7):374–381. doi:10.1038/nrendo.2009.106.

4. Fentahun S, Rtbey G, Nakie G, Andualem F, Tinsae T, Kibralew G, et al. Burden of perceived stress among university students in Africa: a systematic review and meta-analysis. BMC Public Health. 2025;25:2248. doi:10.1186/s12889-025-23533-2.

5. Ubani BC, Akpabio AA, Akpanekpo EI, Umoh VA, Dike FO, Effiong JH. Psychological stress among Nigerian undergraduate students during the COVID-19 pandemic. Ibom Med J. 2023;16(2). doi:10.61386/imj.v16i2.309.

6. Regehr C, Glancy D, Pitts A. Interventions to reduce stress in university students: a review and meta-analysis. J Affect Disord. 2013;148(1):1–11. doi:10.1016/j.jad.2012.11.026.

7. Juniar D, van Ballegooijen W, Kleygrewe G, van Schaik A, Passchier J, Riper H. Stress management interventions for university students in low- and middle-income countries: a systematic review and meta-analysis. Front Digit Health. 2025;7:1603389. doi:10.3389/fdgth.2025.1603389.

8. Fleming KM, Herring MP. The effects of Pilates on mental health outcomes: a meta-analysis of controlled trials. Complement Ther Med. 2018;37:80–95. doi:10.1016/j.ctim.2018.02.003.

9. Tsartsapakis I, Zafeiroudi A, Kouthouris C. Effects of Pilates-based exercise on mental health, psychological well-being, and quality of life: a systematic review and meta-analysis. Sports (Basel). 2026;14(5):171. doi:10.3390/sports14050171.

10. Ahmadi H, Mehravar MR. The effect of an eight-week Pilates exercise regimen on stress management and cortisol levels in sedentary women. J Phys Act Horm. 2019;3(4):37–52.

11. Reis AL, de Oliveira LC, de Oliveira RG. Effects of stretching in a pilates program on musculoskeletal fitness: a randomized clinical trial. BMC Sports Sci Med Rehabil. 2024;16(1):11. doi:10.1186/s13102-024-00808-6.

12. Gaab J, Sonderegger L, Scherrer S, Ehlert U. Psychoneuroendocrine effects of cognitive-behavioral stress management in a naturalistic setting – a randomized controlled trial. Psychoneuroendocrinology. 2006;31(4):428–438. PMID: 16330155.

13. Barnett P, Arundell LL, Saunders R, Matthews H, Pilling S. The efficacy of psychological interventions for the prevention and treatment of mental health disorders in university students: a systematic review and meta-analysis. J Affect Disord. 2021;280(Pt A):381–406. doi:10.1016/j.jad.2020.10.060.

14. Muriago G, Chiccoli A, Papola D, Compri B, Turrini G, Nose M, et al. Mental health in university students: an umbrella review grading the evidence for psychosocial interventions. Evid Based Ment Health. 2026;29(1):e302323. doi:10.1136/bmjment-2025-302323.

15. Klatte R, Strauss B, Flückiger C, Färber F, Rosendahl J. Defining and assessing adverse events and harmful effects in psychotherapy study protocols: a systematic review. Psychotherapy (Chic). 2023;60(1):130–148. doi:10.1037/pst0000359.

16. Fischer S, Strawbridge R, Herane Vives A, Cleare AJ. Cortisol as a predictor of psychological therapy response in depressive disorders: systematic review and meta-analysis. Br J Psychiatry. 2017;210(2):105–109. doi:10.1192/bjp.bp.115.180653.

17. Adam EK, Quinn ME, Tavernier R, McQuillan MT, Dahlke KA, Gilbert KE. Diurnal cortisol slopes and mental and physical health outcomes: a systematic review and meta-analysis. Psychoneuroendocrinology. 2017;83:25–41. doi:10.1016/j.psyneuen.2017.05.018.

18. Stalder T, Kirschbaum C, Kudielka BM, Adam EK, Pruessner JC, Wüst S, et al. Assessment of the cortisol awakening response: expert consensus guidelines. Psychoneuroendocrinology. 2016;63:414–432. doi:10.1016/j.psyneuen.2015.10.010.

19. Ryan R, Booth S, Spathis A, Mollart S, Clow A. Use of salivary diurnal cortisol as an outcome measure in randomised controlled trials: a systematic review. Ann Behav Med. 2016;50(2):210–236. doi:10.1007/s12160-015-9753-9.

20. Rogerson O, Wilding S, Prudenzi A, O’Connor DB. Effectiveness of stress management interventions to change cortisol levels: a systematic review and meta-analysis. Psychoneuroendocrinology. 2024;159:106415. doi:10.1016/j.psyneuen.2023.106415.

21. Sanada K, Montero-Marin J, Alda Díez M, Salas-Valero M, Pérez-Yus MC, Morillo H, et al. Effects of mindfulness-based interventions on salivary cortisol in healthy adults: a meta-analytical review. Front Physiol. 2016;7:471. doi:10.3389/fphys.2016.00471.

22. Koncz A, Demetrovics Z, Takacs ZK. Meditation interventions efficiently reduce cortisol levels of at-risk samples: a meta-analysis. Health Psychol Rev. 2021;15(1):56–84. doi:10.1080/17437199.2020.1760727.

23. Cohen S, Kamarck T, Mermelstein R. A global measure of perceived stress. J Health Soc Behav. 1983;24(4):385–396.

24. Manzar MD, Salahuddin M, Peter S, Alghadir A, Anwer S, Bahammam AS, et al. Psychometric properties of the perceived stress scale in Ethiopian university students. BMC Public Health. 2019;19:41. doi:10.1186/s12889-018-6310-z.

25. Cohen S, Williamson GM. Perceived stress in a probability sample of the United States. In: Spacapan S, Oskamp S, editors. The social psychology of health. Newbury Park (CA): Sage Publications; 1988. p. 31–67. https://eprovide.mapi-trust.org/instruments/perceived-stress-scale-10-items/online-distribution/156366/download

26. Cohen S, Janicki-Deverts D. Who’s stressed? Distributions of psychological stress in the United States in probability samples from 1983, 2006, and 2009. J Appl Soc Psychol. 2012;42(6):1320–34. doi:10.1111/j.1559-1816.2012.00900.x.

27. Lovibond SH, Lovibond PF. Manual for the Depression Anxiety Stress Scales. 2nd ed. Sydney: Psychology Foundation of Australia; 1995.

28. Xin G, Yang S, Wang R, Wang J, Mi S. Development and validation of the academic stressors scale and its short version. Front Psychol. 2026;17:1790872. doi:10.3389/fpsyg.2026.1790872.

29. Chan AW, Boutron I, Hopewell S, Moher D, Schulz KF, Collins GS, et al. SPIRIT 2025 statement: updated guideline for protocols of randomised trials. BMJ. 2025;389:e081477. doi:10.1136/bmj-2024-081477.

30. Eneogu ND, Ugwuanyi CK, Ugwuanyi CS. Efficacy of cognitive behavioral therapy on academic stress among rural community secondary school economics students: a randomized controlled evaluation. J Rat-Emo Cognitive-Behav Ther. 2024;42(2):245–262. doi:10.1007/s10942-023-00508-z.

31. Sustrami D, Susanti A, Putra AWR, Suhardiningsih AS. Cognitive behavioral therapy to reduce academic stress among nursing students: a quasi-experimental study. J Nurs Pract. 2026;9(2):306–314. doi:10.30994/jnp.v9i2.997.

