## Supplementary File 2. Academic Stressors Scale (ASS) and Depression Anxiety Stress Scales (DASS-21) for "Effects of Pilates, cognitive behavioural therapy and their combination on serum cortisol among Nigerian undergraduates: protocol for a four-arm randomised controlled trial"

### APPENDIX 1. ACADEMIC STRESSORS SCALE (ASS; 21 ITEMS)

Instructions: In the past 2 weeks, which of the following have caused you stress? For each statement, select the response that best describes how much stress it caused you.

| **Item** | **Did not cause me stress** | **Slight stress** | **Moderate stress** | **Considerable stress** | **Severe stress that I cannot bear** |
| --- | --- | --- | --- | --- | --- |
| T1. Parents often nag at me, wanting me to be a great person. | ○ | ○ | ○ | ○ | ○ |
| T2. In life, my parents are too strict with me. | ○ | ○ | ○ | ○ | ○ |
| T3. Parents will be annoyed if their test scores are not good. | ○ | ○ | ○ | ○ | ○ |
| T4. Parents blame me. | ○ | ○ | ○ | ○ | ○ |
| T5. Tension with parents. | ○ | ○ | ○ | ○ | ○ |
| T6. Parents always compare me to other people's children. | ○ | ○ | ○ | ○ | ○ |
| T7. My worries about the future. | ○ | ○ | ○ | ○ | ○ |
| T8. I don't have time for anything other than studying, my interests are not satisfied. | ○ | ○ | ○ | ○ | ○ |
| T9. I am not satisfied with my learning results. | ○ | ○ | ○ | ○ | ○ |
| T10. I can't achieve the goals I set for myself. | ○ | ○ | ○ | ○ | ○ |
| T11. I hope to win the respect of others through my grades. | ○ | ○ | ○ | ○ | ○ |
| T12. Classmates often talk about exams. | ○ | ○ | ○ | ○ | ○ |
| T13. When I failed, others mocked me. | ○ | ○ | ○ | ○ | ○ |
| T14. When I am troubled, I have no close friends to talk to. | ○ | ○ | ○ | ○ | ○ |
| T15. I often clash with my peers. | ○ | ○ | ○ | ○ | ○ |
| T16. Want to exceed a peer's academic performance. | ○ | ○ | ○ | ○ | ○ |
| T17. Teacher has set expectations for my future development. | ○ | ○ | ○ | ○ | ○ |
| T18. Teacher assigns more or more difficult learning tasks. | ○ | ○ | ○ | ○ | ○ |
| T19. Teacher criticized me. | ○ | ○ | ○ | ○ | ○ |
| T20. Teacher didn't care about me and almost ignored my existence. | ○ | ○ | ○ | ○ | ○ |
| T21. Teacher always compares me to other peers. | ○ | ○ | ○ | ○ | ○ |

ASS scoring: Each item is scored 0–4 in the order shown. The instrument contains four source domains: parent stress (items 1–6), self-imposed stress (items 7–11), peer stress (items 12–16) and teacher stress (items 17–21). Use the scoring and interpretation approach reported by the original developers.

Population caution: The original validation study was conducted among Chinese high-school students. Its use among Nigerian university undergraduates requires a defensible rationale and should not be described as already validated for this population.

### APPENDIX 2. DEPRESSION, ANXIETY AND STRESS SCALE (DASS-21)

Please read each statement and select 0, 1, 2 or 3 to indicate how much the statement applied to you over the past week. There are no right or wrong answers. Do not spend too much time on any statement.

| **Item** | **0 Did not apply to me at all** | **1 Applied to me to some degree, or some of the time** | **2 Applied to me to a considerable degree, or a good part of the time** | **3 Applied to me very much, or most of the time** |
| --- | --- | --- | --- | --- |
| 1. I found it hard to wind down. | ○ | ○ | ○ | ○ |
| 2. I was aware of dryness of my mouth. | ○ | ○ | ○ | ○ |
| 3. I couldn't seem to experience any positive feeling at all. | ○ | ○ | ○ | ○ |
| 4. I experienced breathing difficulty (e.g. excessively rapid breathing, breathlessness in the absence of physical exertion). | ○ | ○ | ○ | ○ |
| 5. I found it difficult to work up the initiative to do things. | ○ | ○ | ○ | ○ |
| 6. I tended to over-react to situations. | ○ | ○ | ○ | ○ |
| 7. I experienced trembling (e.g. in the hands). | ○ | ○ | ○ | ○ |
| 8. I felt that I was using a lot of nervous energy. | ○ | ○ | ○ | ○ |
| 9. I was worried about situations in which I might panic and make a fool of myself. | ○ | ○ | ○ | ○ |
| 10. I felt that I had nothing to look forward to. | ○ | ○ | ○ | ○ |
| 11. I found myself getting agitated. | ○ | ○ | ○ | ○ |
| 12. I found it difficult to relax. | ○ | ○ | ○ | ○ |
| 13. I felt down-hearted and blue. | ○ | ○ | ○ | ○ |
| 14. I was intolerant of anything that kept me from getting on with what I was doing. | ○ | ○ | ○ | ○ |
| 15. I felt I was close to panic. | ○ | ○ | ○ | ○ |
| 16. I was unable to become enthusiastic about anything. | ○ | ○ | ○ | ○ |
| 17. I felt I wasn't worth much as a person. | ○ | ○ | ○ | ○ |
| 18. I felt that I was rather touchy. | ○ | ○ | ○ | ○ |
| 19. I was aware of the action of my heart in the absence of physical exertion (e.g. sense of heart rate increase, heart missing a beat). | ○ | ○ | ○ | ○ |
| 20. I felt scared without any good reason. | ○ | ○ | ○ | ○ |
| 21. I felt that life was meaningless. | ○ | ○ | ○ | ○ |

DASS-21 scoring note for research staff: Each item is scored 0–3. Depression: items 3, 5, 10, 13, 16, 17 and 21. Anxiety: items 2, 4, 7, 9, 15, 19 and 20. Stress: items 1, 6, 8, 11, 12, 14 and 18. Sum each subscale separately; multiply each subscale raw score by 2 when comparing with the original DASS-42 severity labels. Do not interpret the DASS-21 as a diagnosis.
